# Ophthalmic and hematologic data carry organ-partitioned non-redundant information about systemic disease

**DOI:** 10.64898/2026.12.06.26369798

**Authors:** Ethan Wu, Justin O. Navidzadeh, José-Alain Sahel, Eric P. Xing, Jay Chhablani

## Abstract

The eye and the blood count are both being developed for systemic diagnosis, but whether they carry the same information about disease is untested. In 22,065 MIMIC-IV patients with an ophthalmic diagnosis, we trained matched case-control models on 187 ophthalmic codes, 20 blood count analytes, or both, for 528 systemic conditions. The blood count led on average (mean AUROC 0.631 versus 0.576) and dominated hematologic, infectious, respiratory and neoplastic disease. The eye led or added signal for 106 conditions (20%), concentrated in neurological and microvascular disease, and a joint model outperformed both single modalities for 54 of them. The eye’s stroke signal remained after excluding diabetics and removing post-stroke ocular codes. A similar pattern appeared for 449 conditions diagnosed two or more years after baseline, and in NHANES, which uses graded fundus photographs and has no eye-code entry criterion. The two sources partition the disease phenome by organ.

## Introduction

Retinal imaging and blood-based biomarkers are two of the fastest-moving routes to screening of systemic disease, and they are advancing almost entirely independently of one another. In the retina, the microvasculature and central nervous system can be imaged directly and non-invasively. Over the past decade, oculomics has shown that the eye carries information about cardiovascular, renal, and neurodegenerative disease, in work ranging from deep-learning grading of diabetic retinopathy to retinal prediction of Alzheimer’s disease, biological age, and mortality^1–15^. The complete blood count (CBC) is a routine, near-universal blood test that indexes hematologic, inflammatory, and metabolic state^18^.

The two modalities sample different biology. The CBC reports inflammation, anemia, and platelet activity^18^. The retina shows neural and microvascular tissue directly rather than as a molecular signal in the circulation. This difference makes the eye and the blood more likely to be complementary than redundant, a hypothesis that has not been tested at phenome scale.

To our knowledge, no study has placed another routinely collected modality alongside the eye as a competing predictor across the phenome, or asked whether each carries information the other lacks. Phenome-wide retinal association studies relate individual retinal measures, such as vascular density or retinal layer thickness, to 1,866 incident conditions^51,52^. In the All of Us Research Program, our earlier work linked ophthalmic diagnoses with systemic comorbidities^13,14^. Apparent eye-to-systemic associations are also vulnerable to confounding by healthcare utilization and age, because sicker patients are examined more and accrue more codes, yet few studies test whether an association survives adjustment for how much care a patient receives^20–22^.

Here we characterize the joint relationship between routine ophthalmic data, the CBC, and systemic disease across the disease phenome^23^. We assembled 22,065 patients carrying at least one ophthalmic code in the Medical Information Mart for Intensive Care IV (MIMIC-IV)^24^ and modeled 528 systemic phenotypes. For each, we compared the discrimination achievable from 187 ophthalmic codes, from 20 CBC analytes, and from the two combined. We then asked whether any complementarity is demonstrable by criteria independent of predictive performance, and whether the eye’s contribution survives its two most serious confounds, diabetes as a shared upstream cause and reverse causation.

Finally, we tested whether the same structure holds in the National Health and Nutrition Examination Survey (NHANES), an independent population cohort in which the eye is captured by retinal imaging rather than codes, with no eye-code entry criterion.

## Results

### A phenome-wide landscape of ophthalmic and hematologic signal

We assembled a single-center cohort of all MIMIC-IV patients carrying at least one ophthalmic International Classification of Diseases (ICD) diagnosis (n = 22,065, 9.9% of the source population). Each patient was characterized by 187 binary ophthalmic ICD codes (H00-H59 and 360-379) and by 20 continuous CBC analytes spanning the red-cell indices, platelet count, and the five-part leukocyte differential. Systemic outcomes were defined by mapping all available diagnoses to PheCode v1.2, which covered 87% of ICD rows, yielding 635 systemic phenotypes with at least 150 cases each^25,26^.

For every phenotype we trained three matched models, one on ophthalmic codes, one on CBC analytes, and one on both, in a 1:1 case-control design matched on five-year age band, sex, and race, with feature selection and imputation fit within each fold. Discrimination is reported as cross-validated area under the receiver operating characteristic curve (AUROC) with DeLong confidence intervals^27,28^, paired ΔAUROC between modalities, and Benjamini-Hochberg control of the false discovery rate (FDR)^29^.

A fraction of eye-to-disease and CBC-to-disease relationships are already pre-defined, so we flagged these as tautological (anemia against hemoglobin), expected-manifestation (diabetic retinopathy against diabetes), expected-CBC (hematologic neoplasms), or care-process (dialysis status). This removed 61 of the 635 phenotypes, and a further 46 carried no discriminative signal in any model (Methods). This left 528 phenotypes across 15 organ systems for all subsequent analyses (Figure 1A, Table 1). The tautological and expected phenotypes were kept outside the analysis set as positive controls.

**Figure 1.**
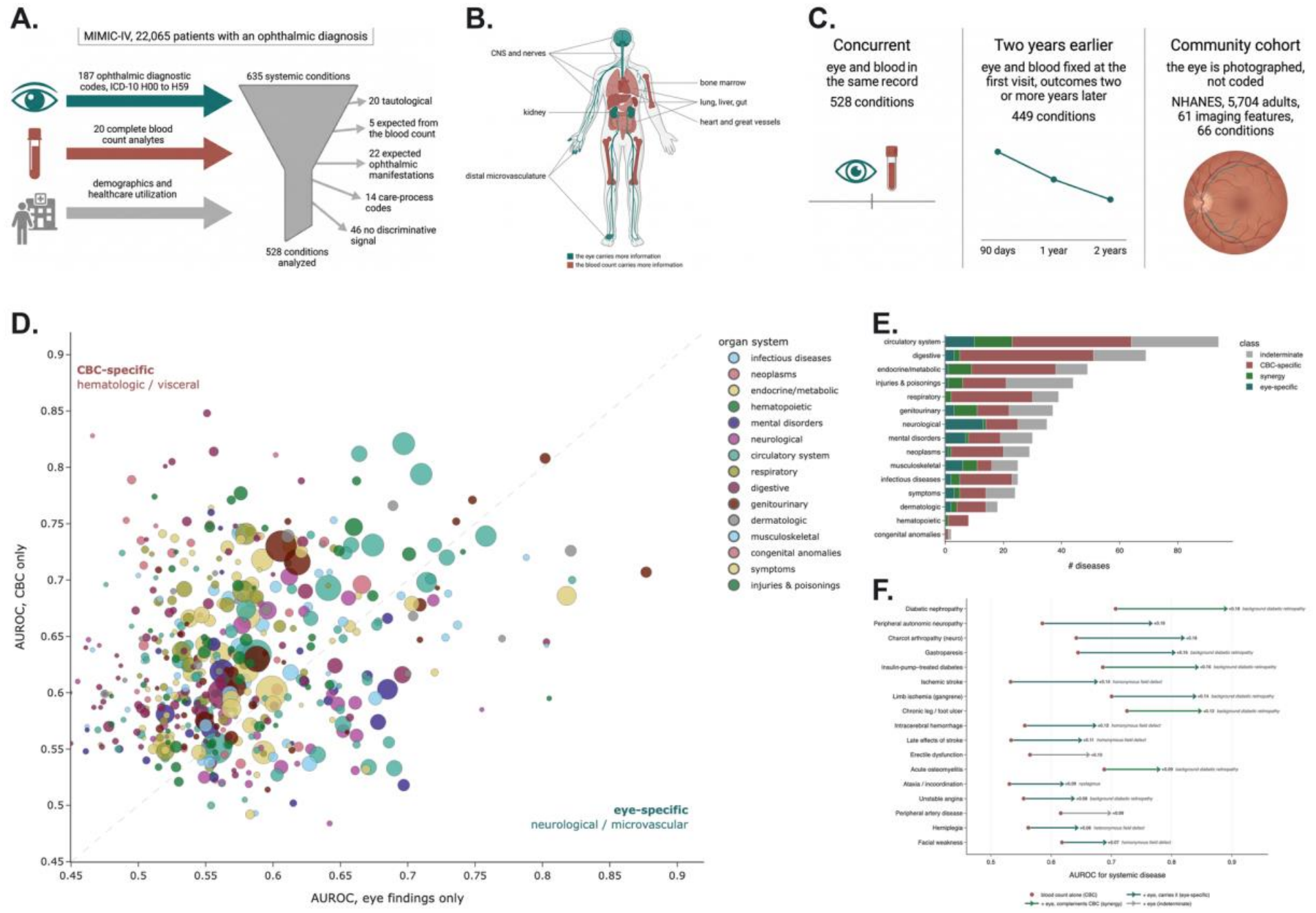
Ophthalmic data and the complete blood count divide systemic disease between them. (A) Study design and the circularity screen. In MIMIC-IV, 22,065 patients carrying at least one ophthalmic diagnosis were characterized by 187 ophthalmic diagnostic codes (ICD-9 360 to 379 and ICD-10 H00 to H59) and 20 complete blood count analytes. Demographics enter this design through 1:1 matching on age band, sex and race, and utilization enters only the index-anchored design in panel C. Of 635 systemic phenotypes with at least 150 cases, 107 were removed before analysis, 61 as circular across four mechanisms and 46 for want of discriminative signal, leaving 528 conditions (screen and tiers in Table 1). (B) What each modality’s territory is. Teal marks regions where ophthalmic data carry more information about disease, clay marks regions where the blood count does. (C) The three designs. Concurrent, with both measurements from the same record across 528 conditions. Two years earlier, with both fixed at the patient’s first ophthalmic encounter and every outcome required at least 730 days later, across 449 conditions. And a community cohort, NHANES, in which the eye is photographed and graded rather than coded, 5,704 adults with 61 imaging features and 66 conditions (agreement across leads in Figure 3D). (D) Eye-only against CBC-only AUROC for each of the 528 conditions. Points above the dashed line are conditions where the CBC discriminates better, and points below it are conditions where the eye does. (E) Modality-class composition by organ system. Across the 528 conditions, 260 are CBC-specific, 162 indeterminate, 54 show synergy and 52 are eye-specific. Indeterminate means the available events cannot distinguish the two modalities, not that they perform equally. (F) What ophthalmic data add on top of the blood count for seventeen exemplar conditions from the upper tail of the gain distribution, annotated with the dominant ophthalmic sign where one is identified, with arrows colored by class (teal eye-specific, green synergy, gray indeterminate). Across all 528 the median gain is +0.005, with the largest gains in neurological and microvascular disease. Models, cross-validation and fold-wise feature construction are in Methods. Panels a to c were created with BioRender.com.

**Table 1.**
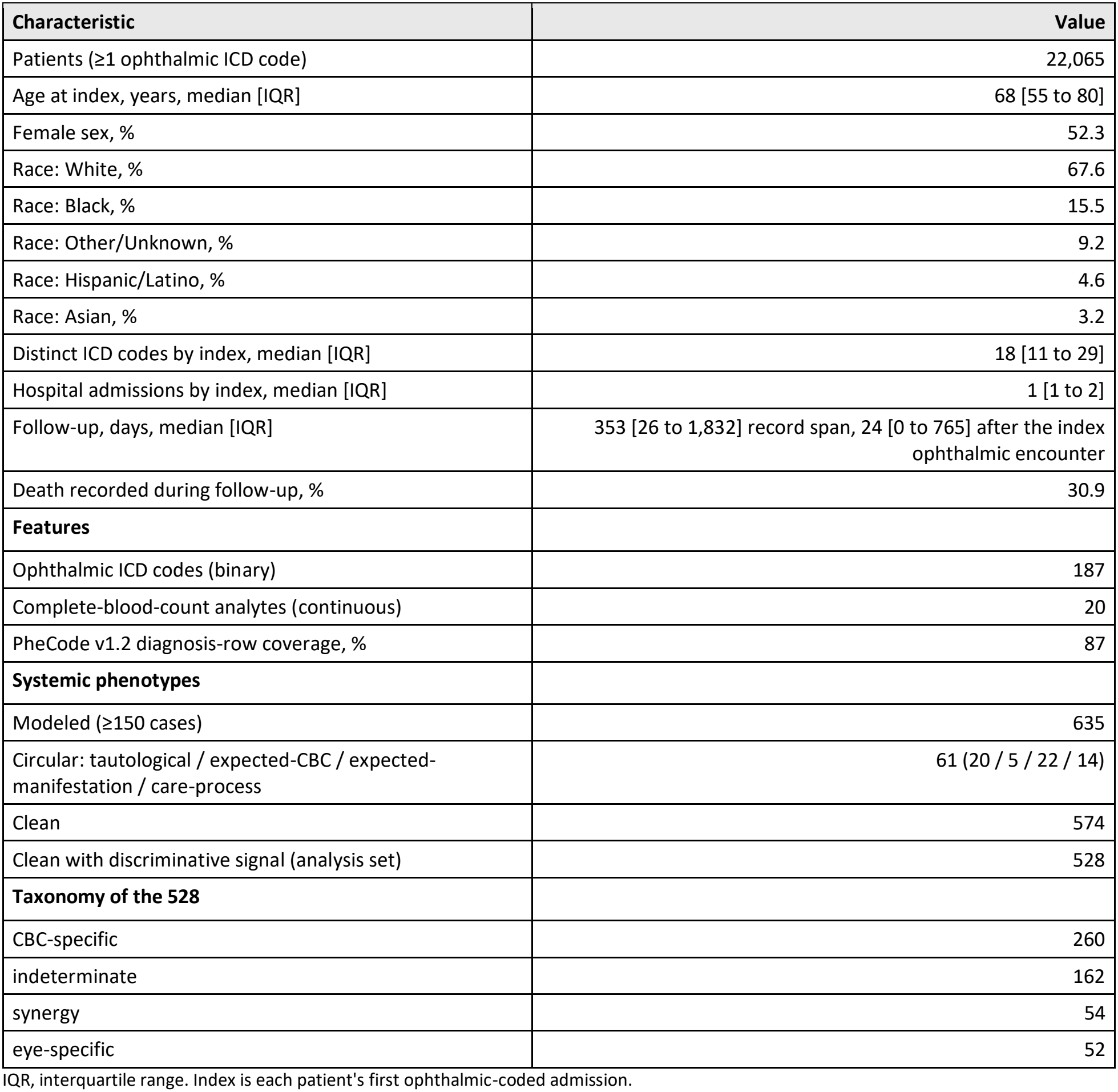
Cohort characteristics and study design.

| **Characteristic** | **Value** |
|---|---|
| Patients (≥1 ophthalmic ICD code) | 22,065 |
| Age at index, years, median [IQR] | 68 [55 to 80] |
| Female sex, % | 52.3 |
| Race: White, % | 67.6 |
| Race: Black, % | 15.5 |
| Race: Other/Unknown, % | 9.2 |
| Race: Hispanic/Latino, % | 4.6 |
| Race: Asian, % | 3.2 |
| Distinct ICD codes by index, median [IQR] | 18 [11 to 29] |
| Hospital admissions by index, median [IQR] | 1 [1 to 2] |
| Follow-up, days, median [IQR] | 353 [26 to 1,832] record span, 24 [0 to 765] after the index ophthalmic encounter |
| Death recorded during follow-up, % | 30.9 |
| **Features** |  |
| Ophthalmic ICD codes (binary) | 187 |
| Complete-blood-count analytes (continuous) | 20 |
| PheCode v1.2 diagnosis-row coverage, % | 87 |
| **Systemic phenotypes** |  |
| Modeled (≥150 cases) | 635 |
| Circular: tautological / expected-CBC / expected-manifestation / care-process | 61 (20 / 5 / 22 / 14) |
| Clean | 574 |
| Clean with discriminative signal (analysis set) | 528 |
| **Taxonomy of the 528** |  |
| CBC-specific | 260 |
| indeterminate | 162 |
| synergy | 54 |
| eye-specific | 52 |

IQR, interquartile range. Index is each patient's first ophthalmic-coded admission.

Across the 528 phenotypes, both modalities carried signal, but their reach differed. The CBC panel reached a higher mean AUROC than the ophthalmic panel (0.631 versus 0.576; Figure 1D), consistent with its direct readout of inflammatory, hematologic, and metabolic state. The combined panel reached a mean AUROC of 0.647. Its paired per-phenotype gain over whichever single modality was better for that phenotype was small, a median of +0.002, positive on a Wilcoxon signed-rank test (p = 8.4 × 10⁻⁵) yet negative in 206 of the 528. The negative cases are most frequent in the eye-specific class (defined below), where added blood-count features dilute a strong ophthalmic signal.

### The eye and CBC partition the phenome by organ system

The 528 phenotypes separated into four classes by which modality carried the signal: 260 CBC-specific (the CBC significantly outperformed the eye), 52 eye-specific (the reverse), 54 synergy (the joint model significantly outperformed both) and 162 indeterminate (no significant difference) (Figure 1E; Table 2).

**Table 2.** Representative systemic phenotypes by modality class.

| **Disease** | **Class** | **Organ** | **N** | **AUROC eye** | **AUROC CBC** | **AUROC eye+CBC** | **Top eye driver** | **Top CBC driver** |
|---|---|---|---|---|---|---|---|---|
| Multiple sclerosis † | eye-specific | neurological | 246 | 0.64 (0.59 to 0.69) | 0.48 (0.43 to 0.53) | 0.60 (0.55 to 0.65) | — | — |
| Peripheral autonomic neuropathy | eye-specific | neurological | 176 | 0.75 (0.70 to 0.81) | 0.59 (0.53 to 0.65) | 0.76 (0.71 to 0.82) | — | — |
| Cerebral artery occlusion (ischemic stroke) | eye-specific | circulatory | 1,946 | 0.69 (0.67 to 0.71) | 0.53 (0.51 to 0.55) | 0.67 (0.66 to 0.69) | homonymous field defect | — |
| Gastroparesis | eye-specific | digestive | 394 | 0.80 (0.77 to 0.83) | 0.64 (0.61 to 0.68) | 0.80 (0.77 to 0.83) | background diabetic retinopathy | Monocytes |
| Nephropathy in systemic disease | synergy | genitourinary | 942 | 0.88 (0.86 to 0.89) | 0.71 (0.68 to 0.73) | 0.89 (0.87 to 0.90) | background diabetic retinopathy | Eosinophils |
| Chronic kidney disease, stage III | synergy | genitourinary | 1,368 | 0.71 (0.69 to 0.73) | 0.68 (0.66 to 0.70) | 0.74 (0.72 to 0.76) | background diabetic retinopathy | Red Blood Cells |
| Insulin pump user ‡ | synergy, care status | endocrine/metabolic | 2,847 | 0.82 (0.81 to 0.83) | 0.69 (0.67 to 0.70) | 0.84 (0.83 to 0.85) | background diabetic retinopathy | Monocytes |
| Congestive heart failure | synergy | circulatory | 3,395 | 0.76 (0.75 to 0.77) | 0.74 (0.73 to 0.75) | 0.80 (0.79 to 0.81) | background diabetic retinopathy | RDW |
| Epilepsy | indeterminate | neurological | 1,246 | 0.55 (0.53 to 0.57) | 0.55 (0.53 to 0.57) | 0.55 (0.53 to 0.57) | — | — |
| Malaise and fatigue | indeterminate | symptoms | 2,054 | 0.60 (0.58 to 0.62) | 0.59 (0.57 to 0.61) | 0.61 (0.60 to 0.63) | visual disturbance | Hemoglobin |
| Atrial fibrillation / flutter | CBC-specific | circulatory | 3,711 | 0.71 (0.70 to 0.72) | 0.79 (0.78 to 0.80) | 0.79 (0.78 to 0.80) | anisocoria | Absolute Monocyte Count |
| Gram-negative septicemia | CBC-specific | infectious | 953 | 0.56 (0.53 to 0.58) | 0.69 (0.67 to 0.72) | 0.69 (0.67 to 0.71) | — | RDW |
| Cirrhosis of liver | CBC-specific | digestive | 352 | 0.59 (0.55 to 0.63) | 0.74 (0.70 to 0.77) | 0.74 (0.71 to 0.78) | background diabetic retinopathy | Neutrophils |
| Respiratory failure | CBC-specific | respiratory | 3,592 | 0.58 (0.57 to 0.59) | 0.74 (0.73 to 0.75) | 0.74 (0.73 to 0.75) | anisocoria | Hemoglobin |

AUROC shown with 95% DeLong confidence interval. Drivers are the dominant ophthalmic code and CBC analyte (top signed-weight feature), shown only where that modality discriminates (AUROC ≥ 0.58) and the disease is in the n ≥ 250 driver atlas, otherwise a dash is shown.
† Multiple sclerosis is eye-specific in the cross-sectional landscape through optic-nerve signs, but its eye signal is a downstream manifestation and does not survive the reverse-causation ablation. It is withdrawn (Figure S1).
‡ Insulin-pump status is a care-status code driven by background diabetic retinopathy and re-identifies diagnosed diabetes rather than detecting occult disease. It is shown as an example of the diabetes confound, not a screening target.

The partition tracks organ system (Figures 1B and 1E). The eye-specific class was enriched for neurological phenotypes, 13 of the 52 eye-specific phenotypes against 22 of the remaining 476 (Fisher odds ratio 6.9, p = 5.4 × 10⁻⁶). Several eye-specific phenotypes, including ischemic stroke, hemiplegia and facial weakness, have visual field defects as their top eye drivers (Figure 1F), and we test whether the stroke signal survives removal of those codes below. The neurological enrichment is consistent with prior reports that neuro-ophthalmic findings co-occur with neurological disease^30,31^. The CBC-specific class was dominated by hematopoietic, infectious, respiratory, and neoplastic disease. For example, 72% of infectious and 88% of hematopoietic phenotypes were CBC-specific. The synergy class, in which both modalities carried non-redundant information, concentrated in genitourinary disease (odds ratio 2.7, p = 0.04), with musculoskeletal, endocrine and metabolic, and circulatory phenotypes next but not significantly enriched.

The organ-mean AUROCs make the partition directional. In most organ systems the CBC led, most strongly in the hematopoietic group (mean CBC AUROC 0.719 versus eye 0.560). One system instead favored the eye, neurological disease, at an organ mean of 0.593 against the blood count’s 0.589. That margin is descriptive only. Across the 35 neurological phenotypes the mean eye-minus-CBC advantage is +0.004, with a bootstrap 95% confidence interval spanning zero (−0.025 to +0.032). The direction rests on the sevenfold enrichment of neurological phenotypes in the eye-specific class and on the mechanism-defined neurological territory (29 phenotypes; Methods), whose median advantage sits 0.083 above the all-phenotype median. Counting the eye-specific and synergy classes together, 106 of the 528 phenotypes (20%) gained discrimination from ophthalmic coding beyond the CBC.

### Ophthalmic and hematologic signals are complementary, not redundant

If eye codes and the CBC re-encoded the same physiology, combining them would add nothing. We tested complementarity in three ways: whether a joint model outperforms both single modalities, whether ophthalmic codes can predict CBC abnormality, and whether eye-by-CBC interactions add signal (Figures 2A–2C).

**Figure 2.**
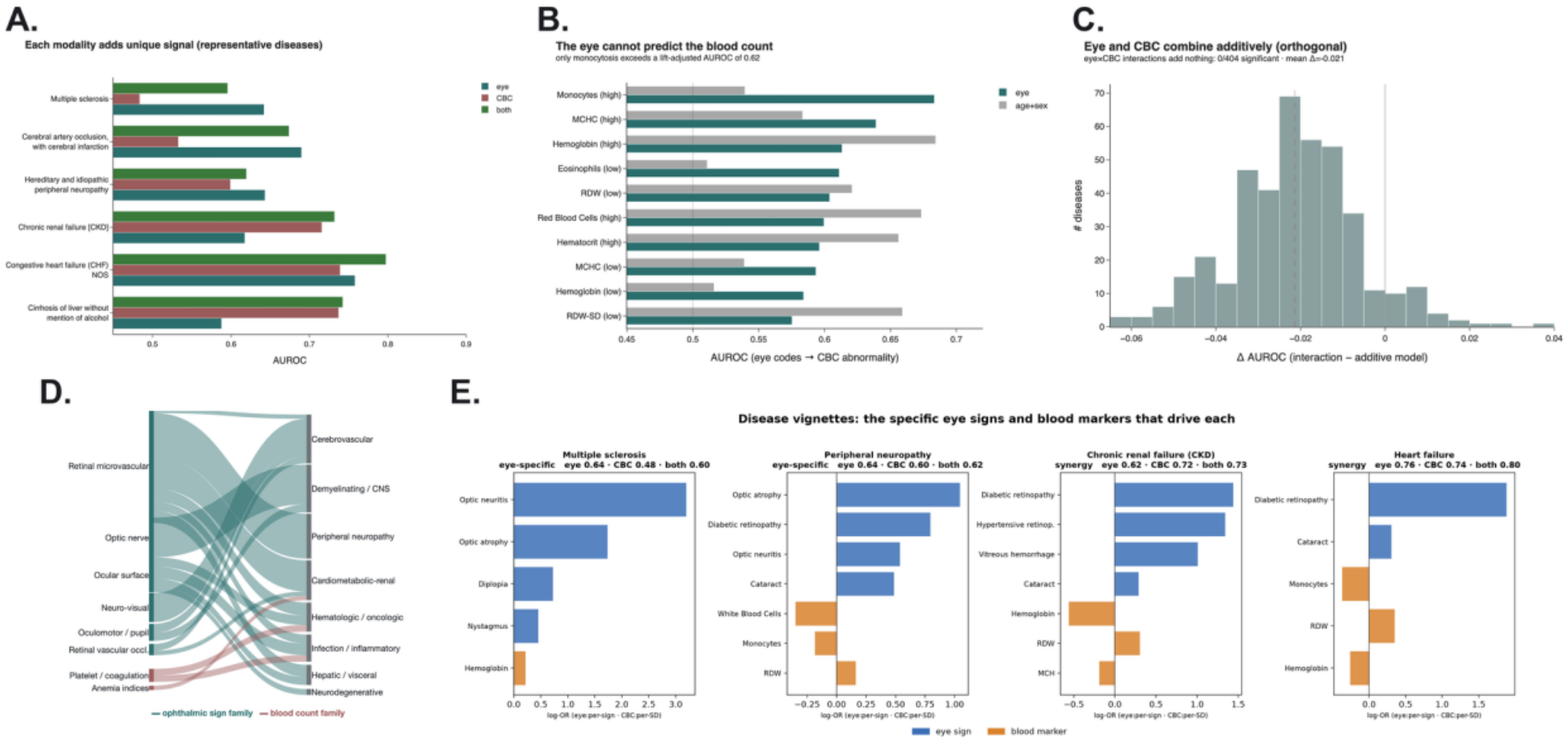
Complementarity, the eye-to-systemic flow map, and per-disease drivers. (A) Eye, CBC, and eye-plus-CBC AUROC for six representative phenotypes. (B) Feature independence. Eye-only AUROC against an age-and-sex baseline for 10 of 40 analyte-tail states. Across all 40, only monocytosis exceeded a lift-adjusted AUROC (0.5 plus the lift over the age-and-sex baseline) of 0.62. (C) Additivity. Adding eye-by-CBC interaction terms does not improve discrimination (mean ΔAUROC −0.021 as originally specified, −0.025 at equal penalty across 410 phenotypes and −0.011 with the penalty tuned per model in the 60 phenotypes with the most cases, nonsignificant in any specification). (D) Eye-to-systemic flow map. Ribbon width is the age- and sex-adjusted log odds ratio between an ophthalmic-sign family or a blood count family and a systemic-disease family. The 19 associations above 0.25 are drawn, of 80 tested, of which 37 were positive. (E) Per-disease drivers for four representative diseases. Bars show log-odds ratios per sign present for ophthalmic codes and per standard deviation for CBC analytes. Multiple sclerosis is eye-specific cross-sectionally through optic-nerve signs, a manifestation examined in Figure S1.

First, 54 phenotypes met the synergy criterion, a joint model exceeding both single-modality models at Benjamini-Hochberg q < 0.05 and ΔAUROC > 0.01 (Methods). Because the same test selects the class and confirms it, the count is true by construction, and the effect sizes below carry the same selection. Within the synergy class, mean AUROC rose from 0.656 for the eye and 0.687 for the CBC to 0.728 for the joint model, with median paired gains of 0.026 over the CBC and 0.061 over the eye. Each modality therefore carries discriminative information the other lacks in these phenotypes.

Second, we asked whether ophthalmic codes are simply a proxy for hematologic state, by predicting each of 40 analyte-tail abnormality states from ophthalmic codes alone. Because the age-and-sex baseline is already high for several analytes (0.684 for high hemoglobin), the appropriate measure is lift over that baseline. Mean lift across the 40 states was 0.006 (median 0.002), with 20 showing no positive lift. The largest lifts were for monocytosis, from an age-and-sex baseline of 0.539 to 0.683, and for low eosinophils, from 0.511 to 0.611. The ophthalmic block is therefore not a good proxy for hematologic state.

Third, we asked whether specific eye-by-CBC feature combinations carry signal absent from either block alone. When we added the full set of interaction terms to an additive model across 404 phenotypes, discrimination did not improve (mean ΔAUROC −0.021, no phenotype significant at FDR < 0.05), and the result held when both models were penalized equally and when each was tuned independently in the 60 phenotypes with the most cases (Methods, Figure 2C). The test remains underpowered for interactions confined to small subgroups.

The two modalities therefore combine in a way an additive model captures, with no interaction structure detectable, yet each contributes signal the other lacks, because they load on physiologically distinct features (Figure 2E). Red cell distribution width, an established prognostic marker, is the most recurrent CBC driver^16,17^, appearing among the top features for 110 CBC-specific phenotypes, followed by the neutrophil count (51), the lymphocyte count and hemoglobin (49 each) and the red-cell count (45). Eye-specific phenotypes instead load on retinal and neuro-ophthalmic codes, with background diabetic retinopathy, glaucoma, cataract, homonymous field defects and diplopia recurring as top drivers (Figures 1F and 2E and Data S1). The age- and sex-adjusted associations between eye-code groups and systemic phenotypes are coherent with shared anatomy and shared upstream causes (Figure 2D). The strongest are retinal microvascular codes with peripheral and autonomic neuropathy (adjusted log-odds +2.82) and with cardiometabolic-renal disease (+1.96), both expected because diabetic microvascular disease drives ocular and systemic codes alike^32,33^. Optic-nerve signs are associated with demyelinating CNS disease (+2.50)^31^ and neuro-visual signs with cerebrovascular disease (+1.82). From cross-sectional associations we cannot distinguish two independent biological axes from two partially independent codings of a shared cause such as diabetes.

### The organ partition survives a two-year separation between eye and outcome

The analyses so far are concurrent, and a partition measured that way could be an artifact of how a single encounter is coded. We therefore re-estimated the entire landscape in an index-anchored design (Figure 1C). Each patient’s ophthalmic codes and CBC were fixed at their first admission with an ophthalmic code, and every outcome was required to occur at least two years later. Follow-up accrued to the end of the record (maximum 14.5 years) with right censoring, so no event was discarded for falling outside a fixed horizon. The circularity screen was applied symmetrically to both arms, leaving 449 phenotypes. Discrimination here is Harrell’s C-index from regularized Cox models, against a baseline of demographics and healthcare utilization. Because per-phenotype event counts are an order of magnitude smaller, this map is exploratory, and the classes are defined by a C-index difference of more than 0.030 without the false discovery rate gate used concurrently. Effects are reported with bootstrap confidence intervals.

Across 449 phenotypes the index-anchored landscape had a similar shape to the concurrent one (Figure 3A), 56 eye-specific (12.5%), 112 CBC-specific (24.9%), 38 synergy (8.5%) and 243 indeterminate (54.1%). The CBC again led on average (median gain over the utilization baseline +0.007 versus −0.002 for the eye), and the eye again led in phenotypes concentrated in vascular, neurological and microangiopathic disease, with advantages up to +0.167. The synergy class spanned several organ systems and again included renal disease, among them nephritis and nephropathy, end-stage renal disease and stage IV chronic kidney disease.

**Figure 3.**
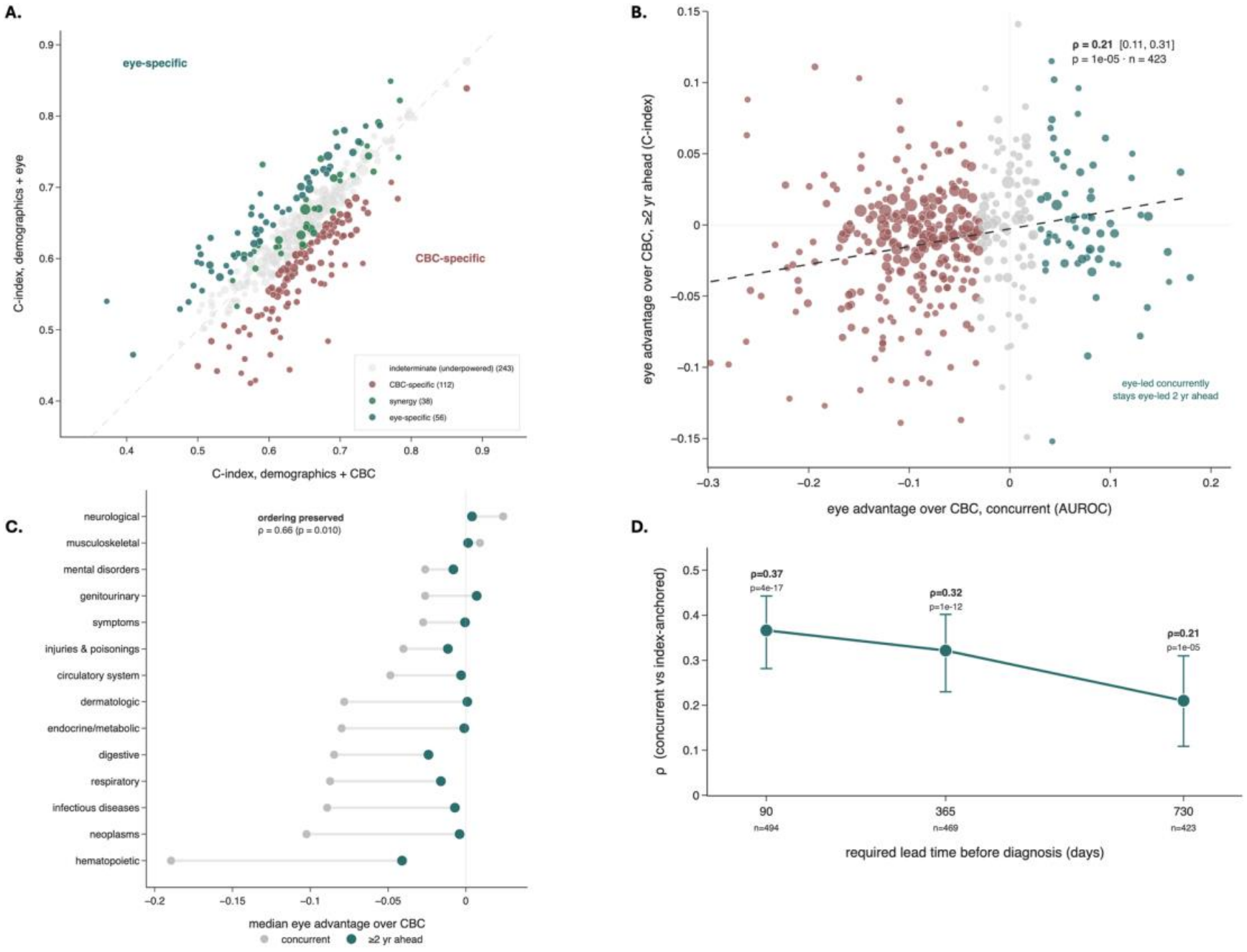
The organ partition survives a two-year separation between eye and outcome (MIMIC-IV). Ophthalmic codes and CBC analytes were fixed at each patient’s first admission with an ophthalmic code, every outcome was required to occur at least two years later, and follow-up accrued to the end of record with right censoring. Phenotypes whose outcome shares vocabulary with either predictor were excluded by the same circularity screen used for the concurrent landscape, leaving 449. (A) The index-anchored landscape, C-index from demographics plus eye against demographics plus CBC. (B) The eye’s advantage over the CBC for the same PheCodes concurrently and at a two-year lead, with no cross-cohort mapping step. (C) Median eye-minus-CBC advantage by organ system in the concurrent and index-anchored designs, with the Spearman correlation between the two orderings. (D) The concordance as a function of the required lead, with 1,000-resample bootstrap confidence intervals.

The same PheCodes are used in both analyses, so the two landscapes can be compared disease by disease (Figure 3B). The eye’s advantage over the CBC was correlated across 423 shared phenotypes (Spearman rho = 0.21, 95% CI 0.11 to 0.31, p = 1.3 × 10⁻⁵). The correlation declined monotonically as the required lead grew, from 0.37 at 90 days to 0.32 at one year and 0.21 at two years, with every interval excluding zero (Figure 3D). The organ-system ordering of the eye’s advantage was also preserved at a two-year lead (Spearman rho = 0.66, p = 0.010; Figure 3C).

### Independent replication in NHANES

The MIMIC-IV discovery is open to three structural objections, a hospital-based single-center cohort, ophthalmic exposure from billing codes rather than imaging, and associations that could be manufactured by differential utilization and coding. We re-ran the analysis in NHANES 2005–2008, a public, population-based national survey in which the eye is observed by digital fundus photography rather than by code. The 61 ophthalmic features comprise diabetic-retinopathy severity graded by the Early Treatment Diabetic Retinopathy Study (ETDRS) scale, retinal lesion and age-related macular degeneration (AMD) features, frequency-doubling perimetry and measured visual acuity, alongside the same 20 CBC analytes used in MIMIC-IV. The taxonomy resembles MIMIC-IV, with 31 CBC-specific, 19 synergy, 11 indeterminate and 5 eye-specific conditions, including four definitional conditions kept as positive controls (diabetes, prediabetes, anemia and iron deficiency) (Figure 4A). The comparison is at the level of organ structure, since the two cohorts define different phenotypes.

**Figure 4.**
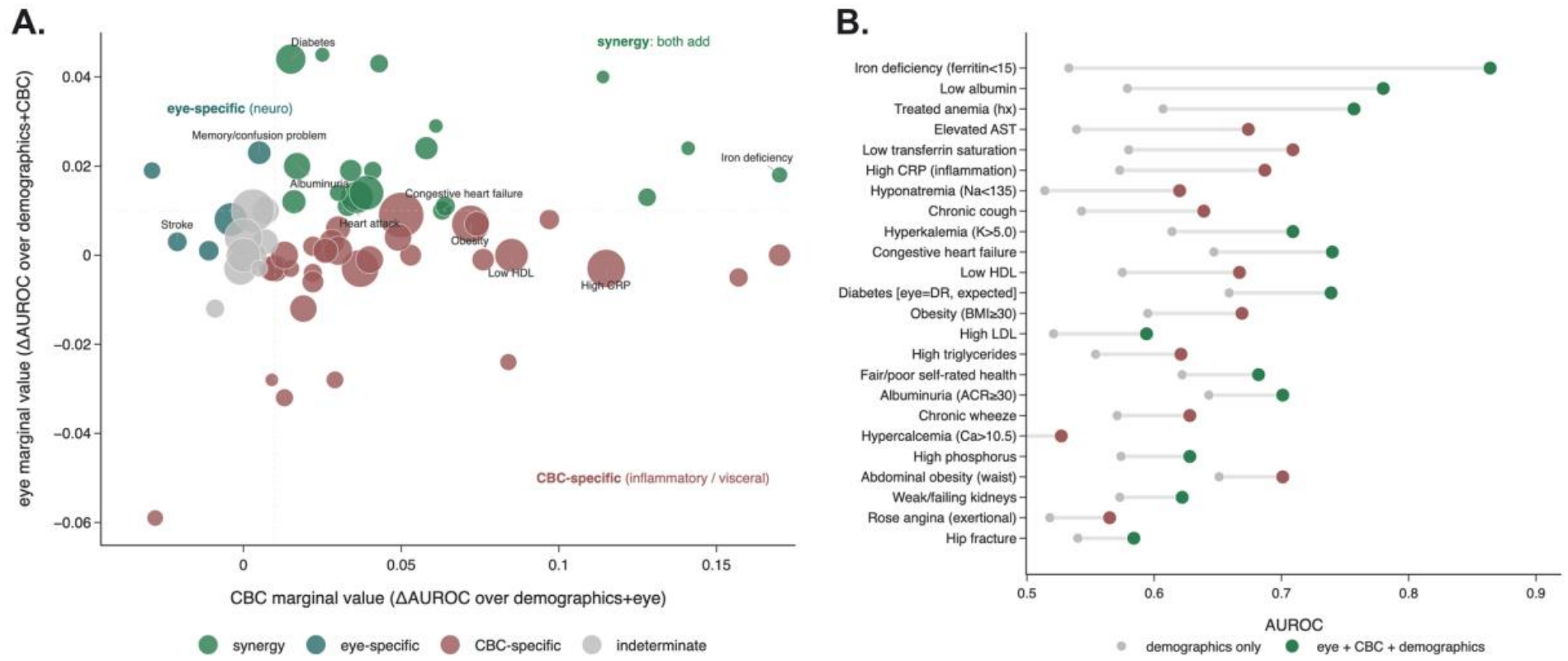
Independent replication in NHANES. NHANES 2005–2008 (n = 5,704, fundus imaging and the same 20 CBC analytes, 66 conditions). (A) The eye’s marginal value over demographics plus CBC against the CBC’s marginal value over demographics plus eye, colored by class. Dotted lines mark the 0.01 AUROC margin. Conditions beyond the axis limit (iron deficiency and anemia) are drawn at its edge. (B) Eye-plus-CBC against demographics for the top-gain conditions, with eye-plus-CBC points colored by class as in (A). Anemia, defined by hemoglobin, is omitted from (B).

Eye and CBC together improved on demographics alone for 48 of 66 conditions at ΔAUROC > 0.01 (median gain across all 66 conditions +0.033; Figure 4B), and for 54 of 66 by any positive margin. With the NHANES examination weights applied, the combination exceeded demographics for 50 of 66 conditions at ΔAUROC > 0.01 (median gain across all 66 conditions +0.039). As in MIMIC-IV, the substantive finding is the partition of where each modality contributes.

The same organ partition recapitulates with a different eye modality and a different population (Figure 4). The eye-specific class is again neurological, with stroke led by the retinal image (eye AUROC 0.699 versus CBC 0.675) and self-reported memory or confusion (0.627 versus 0.608). The synergy class is again cardiometabolic-renal, joined by an iron-deficiency and anemia cluster, and includes diabetes, albuminuria, congestive heart failure, myocardial infarction, angina, prediabetes, self-reported weak or failing kidneys and iron deficiency. The CBC-specific class is again inflammatory, metabolic, hepatic, respiratory, and electrolyte disease, including C-reactive protein, obesity, lipids, liver enzymes, hyponatremia, and elevated blood urea nitrogen (BUN), where the retinal image adds little.

Complementarity again takes the form of a partition rather than a uniform lift. Beyond the better single modality, eye-plus-CBC exceeded the more informative of the two by only a median 0.001 AUROC, so most conditions are single-modality-led, as in MIMIC-IV. At the 0.01 AUROC margin, the eye added beyond the CBC for 21 of 66 conditions and the CBC beyond the eye for 46, with both adding for the 19 synergy conditions.

Circular controls behaved as designed. Anemia, defined by hemoglobin, was discriminated by the CBC at AUROC 1.000 and iron deficiency at 0.85, confirming the framework recovers definitional signal where it must.

### The same territories recur across all three designs

We compared the three designs (concurrent, index-anchored and NHANES) across two territories defined by disease mechanism, neurological and microvascular-renal. Relative to the all-phenotype median of the same design, the eye’s advantage over the blood count was larger for neurological phenotypes concurrently (+0.083, permutation p < 0.0001) and larger for microvascular and renal phenotypes two years before diagnosis (+0.025, permutation p = 0.0003). All six territory estimates favored the eye (Figures 5A–5C), and five were significant against a permutation null drawn from the same design (p from below 0.0001 to 0.041), the exception being the four NHANES microvascular conditions (p = 0.280). The concurrent median eye-minus-CBC advantage across the neurological territory is +0.024 against −0.059 across all phenotypes, so it is the position relative to that baseline that carries the result. At a two-year lead the eye led for peripheral vascular disease, the diabetic foot and neurological disease, and the blood count for infectious and visceral phenotypes (Figures 5D and 5E).

**Figure 5.**
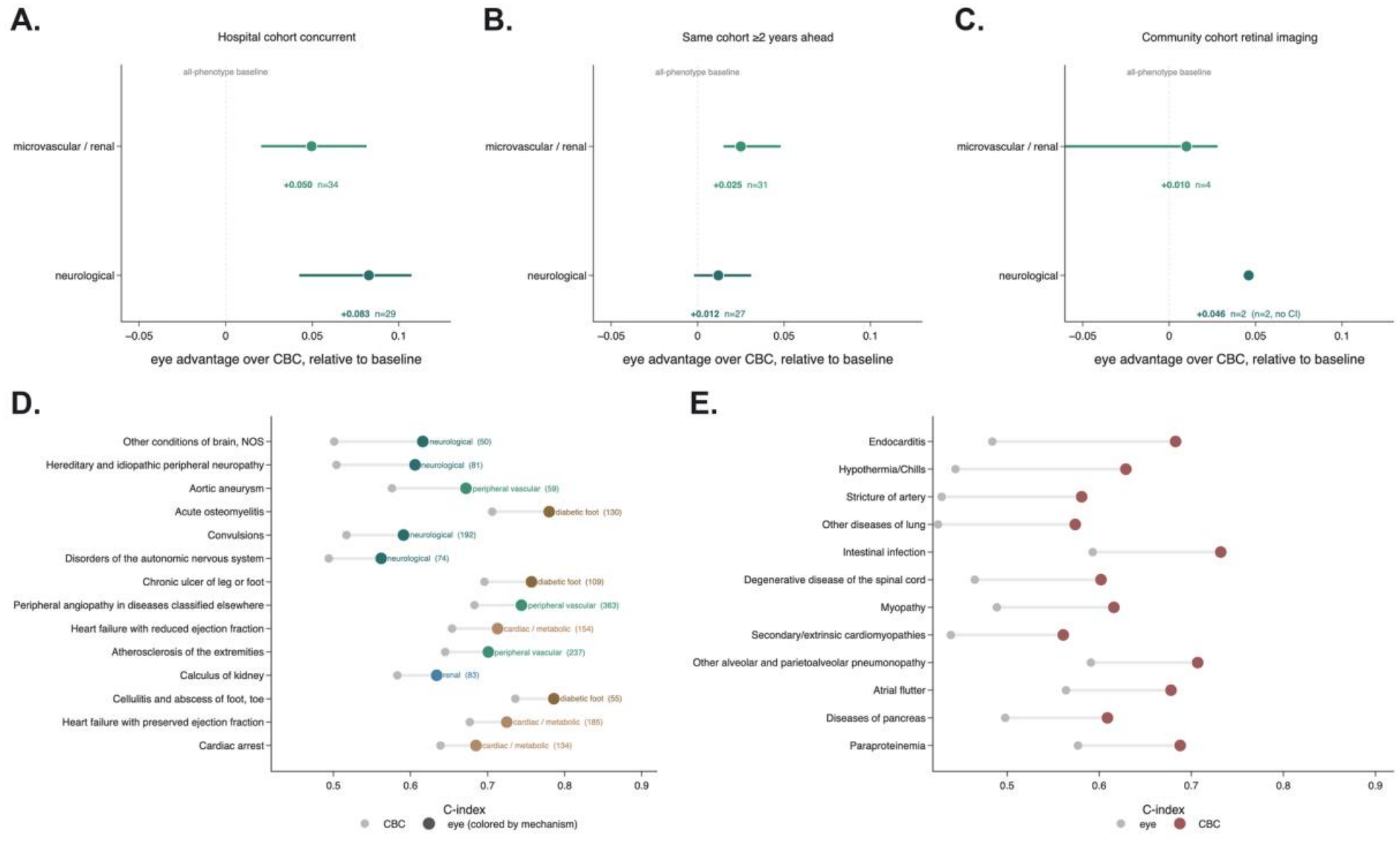
What each modality’s territory is, across three designs. **(A–C)** For neurological phenotypes and for microvascular and renal phenotypes, the median eye-minus-CBC advantage relative to the all-phenotype median of the same design, concurrent (A), index-anchored (B) and NHANES (C), with 2,000-resample bootstrap confidence intervals. The NHANES neurological cell rests on two conditions and is shown without an interval. (D) The phenotypes for which the eye led at a two-year lead, grouped by mechanism rather than by PheCode organ group, which merges microangiopathy with coronary disease. Event counts are given in parentheses. (E) The phenotypes for which the blood count led, at the same lead.

### The eye’s stroke signal survives diabetes exclusion and sequela ablation

We subjected the eye’s unique contribution, its increment over the CBC, to the two confounds most able to manufacture it. The first is diabetes, a shared upstream cause that can drive the retinal code, the systemic outcome, and the CBC at once. The second is reverse causation, in which a coded eye finding is a downstream manifestation of the systemic disease rather than an antecedent signal. Diabetes was tested in both cohorts and reverse causation in MIMIC-IV, with paired DeLong statistics and Benjamini-Hochberg control.

The strongest eye-specific signal, ischemic stroke, survived both stress tests. In MIMIC-IV the eye discriminates stroke better than the CBC (Table 2). After we excluded all 8,145 diabetics and re-matched ICD-coded ischemic stroke within the 13,920 non-diabetics (Methods), the eye’s increment over the CBC was +0.147 (DeLong p < 0.001). Ablating 111 downstream neuro-ophthalmic manifestation codes (Methods) reduced but did not abolish it (+0.077 AUROC gain, p < 0.001), with eye-only AUROC falling from 0.691 to 0.618. The ablation roughly halved the eye’s increment over the CBC, so a substantial part of the stroke signal comes from ocular codes that follow the stroke, while a residual cerebrovascular signal persists after excluding coded diabetes and removing those codes. Multiple sclerosis, tested identically, dissociated the other way. The ablation drove its eye-only AUROC to chance (0.618 to 0.500) and its increment to +0.004 (p = 0.28). The MS signal is mostly coded optic neuritis, and we withdraw it (Figure S1B).

The cardiometabolic eye signal is largely diabetic, which is not necessarily a failure but just the mechanism of disease. The eye’s increment over the CBC for the cardiometabolic-renal cluster collapsed once diabetics were removed. In MIMIC-IV, peripheral neuropathy fell from +0.126 to −0.009, heart failure from +0.016 to −0.006, ischemic heart disease from +0.020 to +0.006, chronic kidney disease from +0.030 to +0.009 and peripheral arterial disease from +0.044 to +0.006 (Figure S1A). The same exemplars lost their eye signal in NHANES (congestive heart failure −0.004, myocardial infarction −0.010). Diabetic retinopathy co-marks the systemic microvascular disease, the neuropathy, nephropathy, and small-vessel disease, so the eye adds where that process is present and not where it is absent.

What remains under the most conservative test is microvascular and cerebrovascular. In non-diabetics, with correction across the 23 NHANES conditions, the eye’s increment over the CBC remained significant for microvascular albuminuria (Δ +0.027, q = 0.007) and self-rated health (+0.022, q = 0.007). The neurological phenotypes are positive but underpowered in this cohort (stroke +0.020, memory +0.016, both q = 0.48), so the cerebrovascular case rests on the larger MIMIC stroke result rather than on NHANES. As a floor, the eye-plus-CBC combination still beat a diabetes-aware baseline (demographics, diabetes status, and HbA1c) for 4 of 23 conditions at FDR < 0.05.

Out-of-sample operating characteristics, calibration and decision curves for six exemplar NHANES conditions are given in Figure S2 and Data S1. The eye’s marginal held-out AUROC followed the same partition, material for albuminuria (+0.046), stroke (+0.028) and memory or confusion (+0.020), and negligible for chronic kidney disease, congestive heart failure and any cardiovascular disease.

## Discussion

This study maps, across the disease phenome, where two of the most popular data streams in medicine carry information about systemic disease. To our knowledge it is the first phenome-wide comparison of routine ophthalmic data and the complete blood count as predictors of systemic disease, and the first to show that the two partition the disease phenome into interpretable organ-system territories. The blood count leads on average and dominates hematologic, infectious, respiratory and neoplastic disease.

Ophthalmic codes lead or add signal for roughly one in five phenotypes, and neurological phenotypes are enriched among them. Three pre-specified tests indicate that the two signals are complementary rather than two measurements of a single severity axis. A similar organ partition then emerges in an independent population cohort in which the eye is imaged rather than coded. Most conditions are led by one modality alone, so the eye exam and the blood count are best understood as two routine readouts that divide the phenome between them rather than as competing biomarkers.

Opportunistic screening from routine data is today mostly blood based. The complete blood count already flags cardiovascular, metabolic, inflammatory, and neoplastic disease through its cellular indices^18^. More recently, blood markers such as neurofilament light, GFAP, and phosphorylated tau have made neurodegeneration accessible to a blood test^19^. These are biochemical readouts. A plasma neurofilament level reports that neuroaxonal injury is occurring, not where or in which vascular bed. The retina is the one tissue in which the central nervous system and its microcirculation can be imaged directly and with spatial resolution^1,2^. AI analysis of the retinal vasculature already predicts incident stroke and myocardial infarction with discrimination comparable to established risk scores^34^. Our results locate the eye’s added information in neurological and microvascular disease, and the clearest evidence is the stroke result under stress testing. The eye’s signal for stroke survives both removal of diabetes and ablation of post-event ocular codes, consistent with retinal markers of cerebral small-vessel disease^35,36^. The eye’s hematologic and visceral information, by contrast, is largely subsumed by the CBC. In practice, this positions the eye as a neurological and microvascular layer on a biochemical blood screen. It also reframes the modest stand-alone operating characteristics. The question is what a fundus image adds to the blood panel a patient already has, rather than whether it screens systemic disease on its own.

The main threat to the MIMIC-IV map is that it reflects how the data were made. Defining the cohort by the presence of an ophthalmic code also conditions on a collider, since eye-coding tracks both illness severity and specialty contact and could induce eye-to-systemic associations by selection. A population sample with no eye-code selection is the direct guard against this. NHANES differs on all of these axes, replacing inpatient coding and eye-code selection with community fundus imaging graded in every participant. Each of the three main objections raised in the Results predicts the structure should dissolve in NHANES. Instead, it holds. Two limits keep this in proportion. Because the convergence concentrates in retinopathy and AMD-related vascular territory, a shared microvascular mechanism, notably diabetes, cannot be excluded as a common cause. NHANES also breaks the codes-not-imaging objection only partly, since its ophthalmic exposure is observer-graded ETDRS and AMD categories rather than continuous imaging-derived retinal biomarkers such as vessel caliber and tortuosity. NHANES is cross-sectional, so it bears on the concurrent partition only. The index-anchored result is a within-MIMIC finding and needs longitudinal replication.

The main confounder for the cardiometabolic signal is diabetes, a shared common cause that can drive the retinal code, the systemic outcome, and the CBC abnormalities at once, and so manufacture the complementarity pattern we observe without any diabetes-independent eye signal. The pre-specified stratification confirms the confound where it should be strongest and isolates a residue it cannot explain. For the cardiometabolic-renal cluster the apparent eye signal largely re-identifies diagnosed diabetes, and the synergy class there is best read as two non-redundant codings of a shared diabetic process. What survives is led by cerebrovascular and microvascular-renal disease, consistent with reports that retinal microvascular abnormalities track renal dysfunction independently of diabetes^37^.

Diabetes-independence here means independence from coded diabetes only, since MIMIC-IV non-diabetics are merely ICD-negative and undiagnosed dysglycemia may remain, with the lab-defined NHANES stratum a partial guard. The cross-sectional design also cannot exclude reverse causation for the surviving neurological signal, which the manifestation ablation addresses but cannot settle. The eye-plus-CBC combination survives diabetes adjustment, but largely on the strength of the CBC’s broad diabetes-independent signal, and the retina-as-window-on-the-brain reading is offered as a mechanistic hypothesis rather than an established claim.

### Limitations of the study

The main limitation is that the discovery cohort is single-center and hospital-based. Intensive care was involved in 16.2% of its admissions and in 22.2% of those carrying an ophthalmic code, and 31% of patients have a recorded date of death, so we cannot say these results carry to ambulatory screening. Entry required an ophthalmic code, which depends on how ill a patient was and on whether they reached an eye specialist, so conditioning on it can create associations that are not biological. The index-anchored models adjust for utilization, but that measure counts contacts without distinguishing their type. The concurrent landscape has no utilization adjustment at all, so coded associations there may track access to care. Timing and coding also bias the comparison. Each patient’s CBC is their most recent count, so a count drawn after disease onset can flatter the blood count in the comparison where we report it leading. Ophthalmic codes are pooled across admissions in the same way, so in the concurrent landscape either block can carry information recorded after the diagnosis. Ophthalmic exposure is coded rather than imaged, which undercounts eye findings and pushes the partition toward the null. For non-redundancy, which rests on a null result, coding cuts the other way, and imaging-derived features would test it more directly. We cannot rule out a small ocular signal in the CBC-specific phenotypes, and coded data cannot separate a retinal mechanism from an optic-nerve one. The record also starts when a patient reaches this hospital. A diagnosis first seen here may have been managed elsewhere first, and the manifestation ablation bounds that without removing it.

In the index-anchored analysis, requiring two years of separation leaves 5,648 of 22,065 patients, those who survived that long and stayed in the record. The index-anchored classes are effect-size strata with no false-discovery gate, and agreement with the concurrent landscape falls from a Spearman correlation of 0.37 at 90 days to 0.21 at two years. In NHANES, diabetes is a positive control rather than a discovery, four synergy conditions rest on fewer than 100 cases, and most outcomes are self-reported physician diagnoses, which depend on access to care. Held-out operating points are modest, with albuminuria reaching a sensitivity of 0.44 at a specificity of 0.81. These results show where ophthalmic data are worth acquiring. They are not a deployment-ready screen.

Routine ophthalmic data and the complete blood count partition the disease phenome along interpretable organ-system lines, a structure found in hospital codes and seen in part in a population survey with graded fundus photographs. Ophthalmic data add most to the blood count in neurological and microvascular disease. A prospective, imaging-based cohort could now evaluate this directly.

Whether the neurological signal that survived ablation reflects an antecedent retina-to-brain link or, in part, downstream ocular sequelae is the central open question for that work.

## Methods

This work is a secondary analysis of two existing de-identified human-participant resources and involved no new data collection. MIMIC-IV was approved by the institutional review boards of Beth Israel Deaconess Medical Center and MIT, with individual consent waived because all protected health information had been removed. Access is restricted to credentialed users under a data-use agreement, which the analyzing authors completed. NHANES cycles 2005–2006 and 2007–2008 were approved by the National Center for Health Statistics Research Ethics Review Board, and all participants provided written informed consent.

### Data source and study cohort

All discovery analyses used MIMIC-IV v3.1 (hospital module)^24,38,39^. The base cohort comprised every patient with at least one ophthalmic diagnosis code, defined from the ICD vocabulary as ICD-9-CM codes 360-379 and ICD-10-CM codes in the H00-H59 chapter, applied identically across all analyses. This yielded 22,065 patients. Demographics (anchor age, sex), self-reported race (the modal race across a patient’s admissions), and date of death were drawn from the patient and admission tables.

### PheCode phenotyping

Systemic outcomes were defined with the PheWAS PheCode v1.2 maps^25,26,40^, using the ICD-9-CM and ICD-10-CM map tables together with the phenotype-information table for descriptions and organ-system groups. Codes were normalized by upper-casing and removing periods, then matched exactly before rolling up by trimming trailing characters until a PheCode was found or the code fell below three characters, the standard hierarchical PheCode behavior. Within each vocabulary this resolves a code to its parent category, mainly by dropping ICD-10-CM seventh-character extensions, and an audit of the 13,300 distinct MIMIC-IV codes resolved this way found none that crossed an ICD chapter. This achieved 87% diagnosis-row coverage. Sense-organ (eye and ear) phenotypes were retained but flagged and excluded as outcomes, since the eye is the feature side of every model. A phenotype was eligible as an outcome if it carried a description and an organ-system group, was not in the sense-organs group, and had at least 150 cases, giving 635 systemic phenotypes eligible for modeling.

### Feature construction

A code had to appear in at least 10 training patients to enter the feature matrix. The 187 codes are those carried by at least 20 patients in the cohort, and within a phenotype’s matched set a median of 30 codes (range 8 to 229) reached the 10-patient threshold. CBC analytes were reduced to the most-recent value per patient and analyte. Analytes observed in at least 40% of the cohort were retained, giving a 20-analyte panel (red-cell indices, white-cell count and the five-part differential as percentages and absolute counts, and platelets). Missing values were imputed in-fold using the training-partition median for each analyte, falling back to the global analyte median where a fold lacked any observation. Missingness indicators were deliberately omitted so as not to import utilization signal into the CBC block.

### Matched case-control design and leakage controls

For every phenotype, cases were ophthalmic-cohort patients carrying that PheCode, and controls were drawn 1:1 by exact stratum matching on five-year age band, sex, and race. Sex-specific phenotypes (more than 95% of cases one sex) were handled by restricting the control pool to that sex and dropping sex from the matching key, avoiding degenerate strata. A disease was modeled only if at least 150 matched pairs could be formed. Because every subject contributes once per disease, stratified five-fold cross-validation is subject-safe. All three leakage-sensitive steps, ophthalmic vocabulary selection, CBC median imputation, and model fitting, were confined to the training fold within each split of the concurrent landscape. Four analyses deviate, building the vocabulary and imputation once on the full eligible set: the cross-predictability test (vocabulary threshold 50 patients), the interaction test, the index-anchored landscape and the diabetes stratification (20 patients rather than 10). Both steps are label-blind. To check that this did not affect the index-anchored landscape, we refit it with both steps moved inside each training fold. In one fold for each of four phenotypes the regularized fit failed numerically, and that fold was refitted on a penalty path ending at twice the original smallest penalty. Base and CBC C-indices were unchanged (median absolute change 0.0002 and 0.0003), the eye C-index moved by a median of 0.002 and was not inflated by the original preprocessing (mean change +0.0003), and concordance with the concurrent landscape was unchanged (Spearman rho 0.207 after the refit, against 0.210 in the main analysis). The eye-specific count moved from 56 to 57, and 29 of 449 phenotypes changed class, 23 of them within 0.01 of a class threshold, consistent with these classes being descriptive strata rather than tested claims.

### Predictive models

Within each fold we fitted three gradient-boosted models, ophthalmic-only, CBC-only, and the concatenated eye-plus-CBC matrix, using a histogram gradient-boosting classifier (maximum 150 iterations, early stopping on a 15% internal validation fraction)^41,42^. Out-of-fold predicted probabilities were pooled across folds for evaluation. The interaction analysis instead used L2-penalized logistic regression with standardized CBC covariates, as those analyses target interpretable linear coefficients rather than maximal discrimination.

### AUROC inference

Discrimination was summarized by AUROC with analytic confidence intervals and paired comparisons computed by the fast DeLong method^27,28^. For each disease we obtained per-model AUROC, its DeLong variance, the 95% Wald confidence interval, a one-sided test that AUROC exceeds 0.5, and paired ΔAUROC tests between models using the covariance-aware standard error. Across diseases, p-values were converted to q-values by Benjamini-Hochberg control of the false discovery rate^29^ within pre-specified families (signal, both-versus-CBC, both-versus-eye, and eye-versus-CBC). The disease taxonomy was then assigned by gating on FDR-significant ΔAUROC. Diseases with no signal in any model (q ≥ 0.05) were unclassified and removed before analysis (46 phenotypes). Synergy requires the combined model to exceed both modalities (q < 0.05 and ΔAUROC > 0.01 against each). Eye-specific and CBC-specific require a significant signed eye-versus-CBC gap, otherwise indeterminate. A stricter version of the gate, which applies Benjamini-Hochberg control to the larger of the two p-values for each phenotype, gives 43 synergy phenotypes and 96 that are eye-specific or synergy, with the same organ pattern. The organ-system enrichment Fisher tests are reported as nominal, exploratory p-values and are not FDR-adjusted across the organ-system by class grid.

### Automated circularity detection

To avoid curating tautologies, circularity was tagged algorithmically, and phenotypes were flagged rather than silently dropped, with the principal analysis restricted to clean diseases. Four mechanisms were distinguished. Tautological phenotypes, whose diagnosis is itself a blood-count abnormality (the anemias, cytopenias and cytoses, polycythemia, agranulocytosis), were flagged by a lexicon of CBC-definitional terms, including plural and plain-language forms such as deficiency anemias and decreased white blood cell count (20 phenotypes). Expected CBC phenotypes, the hematologic neoplasms, were flagged separately because the CBC is strongly abnormal, but the count is not the definition (5 phenotypes). Expected-manifestation phenotypes are those where an ophthalmic feature is the ocular sequela of the systemic disease, such as diabetic or hypertensive retinopathy. These were detected generically, by a shared word-root of at least six characters between the disease name and an ophthalmic code title, with a stop-word list excluding generic terms. A phenotype was tagged when ablating these manifestation codes dropped the eye-only AUROC by at least 0.05 (22 phenotypes).

Single-analyte dominance was recorded but did not force a tautological label. Care-process phenotypes, whose PheCode records a treatment status or an encounter rather than a disease, such as long-term anticoagulant use, dialysis and chemotherapy, were flagged as a fourth mechanism (14 phenotypes).

Manual review identified insulin-pump status (PheCode 250.3) as one the lexicon missed. We retained it in the 528, and removing it leaves 527 conditions without changing any conclusion.

### Three tests of complementarity

Complementarity was operationalized as three falsifiable claims. For non-redundancy, the eye-plus-CBC model significantly exceeds each modality alone for synergy diseases (the both-versus-CBC and both-versus-eye DeLong contrasts at FDR < 0.05). For cross-predictability, we tested whether ophthalmic codes carry information about CBC abnormality beyond demographics. For each of 40 analyte-tail states, we compared an eye-feature model against an age-and-sex baseline, anchoring the conclusion on lift over that baseline rather than absolute AUROC. For interaction, we compared out-of-fold AUROC of an additive logistic model (the top 15 eye main effects plus standardized CBC main effects) against the same model augmented with all eye-by-CBC product terms, with in-fold standardization and BH-FDR across diseases. Because that specification penalized the interaction model more heavily than the additive baseline (C = 0.5 against C = 1.0), we repeated the comparison two further ways. In the first, both models were fitted at a common penalty of C = 1.0. In the second, the penalty was selected independently for each model by inner three-fold cross-validation over a common grid, in the 60 phenotypes with the most cases. Both re-runs used the same folds, standardization and BH-FDR procedure as the original. Results for all three specifications are given in the Figure 2 legend.

### Index-anchored landscape

The landscape was re-estimated with the exposure fixed in time. For each patient the index was the first admission carrying an ophthalmic code. Ophthalmic codes and CBC analytes were taken as of that index and nothing recorded afterwards was used. For every phenotype, patients already carrying that phenotype at or before the index were excluded as prevalent, and an outcome was counted only if its first occurrence fell at least 730 days after the index. Patients whose first occurrence of a phenotype fell within those 730 days were excluded from that phenotype’s analysis rather than counted as non-events, and the risk period began at day 730, so time to event was measured from the end of that window. Follow-up then accrued to the last recorded encounter, a maximum of 14.5 years, with right censoring at that point. Patients with less than 730 days of follow-up after the index were not eligible.

Discrimination was estimated with regularized Cox models (elastic net, l1 ratio 0.9) in five-fold cross-validation, and Harrell’s C^44^ was computed on the pooled out-of-fold risk scores for demographics with utilization alone, with the eye added, with the CBC added, and with both. Phenotypes were retained if they had at least 40 events and at least 100 non-events. Each phenotype was put through the concurrent eligibility rule, a PheCode v1.2 description and organ group with sense-organ phenotypes excluded, and the same circularity screen, leaving 449 of 533. Phenotypes were assigned to classes by effect size alone, a two-sided C-index difference of more than 0.030 between the eye and the CBC, with the synergy class requiring the combined model to exceed both single modalities by more than 0.015. With a median of 107 events per phenotype, the index-anchored classes are descriptive strata rather than tested claims. Per-phenotype uncertainty came from a 400-resample bootstrap over patients, resampling patients rather than phenotypes so that the models being compared were scored on identical replicates. Concordance between the concurrent and index-anchored landscapes was computed as the Spearman correlation of the eye-minus-CBC advantage over phenotypes present in both, with 1,000-resample bootstrap intervals, and repeated at required leads of 90, 365 and 730 days. Territory tests compared each territory’s median advantage against a permutation null of randomly chosen phenotype sets of the same size drawn from the same design, with 20,000 permutations, and its confidence interval from 2,000 bootstrap resamples. Territories were defined by disease mechanism from the phenotype description rather than by PheCode organ group, because the PheCode grouping splits cerebrovascular disease and the dementias out of the neurological group and merges microangiopathy with coronary disease. Lexical matches that are not mechanistic members were excluded, namely poisonings, neoplasms, gastrointestinal ulcers, myeloproliferative disease, paralytic ileus and spondylosis without myelopathy. The sets contain 29 neurological and 34 microvascular or renal phenotypes concurrently, 27 and 31 index-anchored, and 2 and 4 in NHANES, and are listed in Table S1 and Data S1. Substituting the PheCode organ grouping for the mechanism sets gives the same concurrent neurological offset of +0.083 across its 35 phenotypes, so the contrast does not depend on how the sets are drawn.

### NHANES cohort

The replication cohort was the National Health and Nutrition Examination Survey (NHANES) cycles 2005–2006 and 2007–2008, which included digital retinal imaging^45^. We analyzed the 5,704 adults with both a gradable fundus photograph and a complete blood count. Ophthalmic exposure comprised 61 features, diabetic-retinopathy severity graded by the Early Treatment Diabetic Retinopathy Study (ETDRS) protocol^46^, individual retinal lesions and age-related macular degeneration features, frequency-doubling-technology perimetry, and measured visual acuity. The blood features were the same 20 CBC analytes used in MIMIC-IV. We phenotyped 66 systemic conditions from the survey’s examination, questionnaire, and laboratory components. For each we compared the cross-validated discrimination of demographics alone, demographics plus eye, demographics plus CBC, and demographics plus both, using the same classifier (here with a maximum of 200 iterations), in-fold median imputation, and DeLong and Benjamini-Hochberg machinery as in the discovery cohort. Conditions were assigned to classes by a 0.01 AUROC margin without a significance gate: synergy where the joint model exceeded each single modality by more than 0.01, and otherwise eye-specific or CBC-specific where one modality exceeded the other by more than 0.01. Survey examination weights were applied in a sensitivity analysis. NHANES differs from MIMIC-IV in population, ophthalmic modality, and confounding structure.

### Diabetes stratification and manifestation ablation

To separate a diabetes-independent eye signal from re-identification of diagnosed diabetes, we ran a pre-specified diabetes-stratified analysis in both cohorts. All contrasts were tested by paired DeLong statistics with Benjamini-Hochberg control across the 23 well-powered NHANES conditions. We report FDR-surviving counts as primary, with each condition’s ΔAUROC in Data S1. In NHANES, a participant was classed diabetic on a self-reported diagnosis, HbA1c of at least 6.5%, or fasting glucose of at least 126 mg/dL (1,188 of 5,704). Restricting to a panel of 23 clinically relevant, non-circular conditions (each with at least 25 cases and 25 controls, with diabetes, prediabetes, anemia, and iron deficiency excluded as definitional), we tested whether eye-plus-CBC plus demographics exceeded a baseline augmented with diabetes status and HbA1c, and whether, within non-diabetics only, the eye added beyond the CBC. In MIMIC-IV, diabetics were identified by ICD-9 250.x or ICD-10 E08–E13 (8,145 of 22,065) and excluded from both the case set and the matched control pool, and the matched case-control design was re-run within the 13,920 non-diabetics for a neurological and cardiometabolic panel (at least 80 matched cases per condition). Panel increments are differences between mean five-fold AUROCs, reported without significance tests. Ischemic stroke and multiple sclerosis were tested in the ablation analysis below.

Panel conditions were defined directly from ICD codes rather than PheCodes, so their case counts differ from the landscape. Ischemic stroke was ICD-9 434 or 436 or ICD-10 I63 (2,482 matched cases, 1,429 among non-diabetics), against 1,946 for the PheCode cerebral artery occlusion with cerebral infarction in Table 2. Because MIMIC demographics are matched out by design, the MIMIC contrast is the eye and CBC discrimination and the eye’s increment over the CBC rather than a gain over a demographic baseline.

To test whether the surviving neurological eye signal is antecedent or a downstream ocular sequela, we re-estimated ischemic stroke and multiple sclerosis, defined by ICD code as in the stratification, after removing 111 neuro-ophthalmic sequela codes from the ophthalmic vocabulary. These comprised visual-field defects and homonymous hemianopia, diplopia, optic neuritis and atrophy, papilledema, nystagmus, transient visual loss, and retinal vascular occlusion. For each phenotype, in the full and non-diabetic matched sets, we computed eye-only and eye-plus-CBC AUROC with the full and ablated vocabularies and tested the differences and the eye-over-CBC increment with paired DeLong statistics.

### Operating characteristics

To avoid in-sample optimism we evaluated six exemplar NHANES conditions (chronic kidney disease, albuminuria, memory or confusion, any cardiovascular disease, congestive heart failure, and stroke) out-of-sample. The two survey cycles were used as train and test folds in both directions, and the operating threshold was the Youden-optimal point of the training cycle applied to the held-out cycle. We report held-out AUROC and observed sensitivity, specificity, positive and negative predictive values with 600-sample bootstrap confidence intervals. We assessed calibration with the Brier score and a 10-bin expected calibration error with a reliability curve, and computed a decision curve^47^ as net benefit over a threshold-probability grid against treat-all and treat-none. We additionally report the demographics-plus-CBC model alongside demographics-plus-eye-plus-CBC to isolate the eye’s marginal AUROC. These are single-survey, cross-sectional estimates reported to characterize rather than validate potential utility, and survey weighting was not applied here.

### Software and reproducibility

Analyses were implemented in Python with NumPy^48^, pandas^49^, scikit-learn^41^, scikit-survival^43^, SciPy^50^. The DeLong AUROC variance and covariance, paired ΔAUROC tests, and Benjamini-Hochberg control were implemented locally and unit-tested against an independent AUROC implementation. All random operations were seeded, and the phenome-wide scan ran in parallel across phenotypes with incremental, resumable writes. Under the data-use agreement no row-level MIMIC table was exported. Reported figures derive from aggregate per-phenotype result files. Code to reproduce all analyses is available as described in the Code availability statement.

## Data availability

MIMIC-IV v3.1 is available to credentialed users under a data-use agreement through PhysioNet (https://physionet.org/content/mimiciv/). NHANES 2005–2006 and 2007–2008 data are publicly available from the National Center for Health Statistics, US Centers for Disease Control and Prevention (https://www.cdc.gov/nchs/nhanes/). The aggregate per-phenotype result files underlying all figures and tables, comprising per-model AUROCs, class assignments, effect sizes, counts, and q-values, are provided as Data S1 and at github.com/ethanwu2011/cbc-eye-phenome. In accordance with the MIMIC data-use agreement, no row-level patient data are redistributed.

## Code availability

All analysis code is available at github.com/ethanwu2011/cbc-eye-phenome.

## Acknowledgments

We thank the MIT Laboratory for Computational Physiology and PhysioNet for curating and releasing MIMIC-IV, and the National Center for Health Statistics at the US Centers for Disease Control and Prevention for making NHANES publicly available. E.W. and J.O.N. were supported by the National Institute of General Medical Sciences of the National Institutes of Health under award number T32GM144300. The content is solely the responsibility of the authors and does not necessarily represent the official views of the National Institutes of Health.

## Author contributions

E.W. conceived and designed the study. E.W. and J.O.N. developed the analysis pipeline, performed the analyses, and wrote the manuscript. They contributed equally. J.-A.S., J.C., and E.P.X. supervised the work and critically revised the manuscript. J.-A.S. and J.C. provided clinical and ophthalmic guidance, and E.P.X. provided machine-learning guidance. J.C. and E.P.X. provided project oversight as corresponding authors. All authors reviewed and approved the final manuscript.

## Declaration of generative AI and AI-assisted technologies in the manuscript preparation process

During the preparation of this work, the authors used large language models (Opus 5.5 and Sonnet 5.0) in order to help draft initial analysis and figure code and some written statements. After using these tools, the authors reviewed and edited the content as needed and take full responsibility for the content of the published article.

## Supplemental information

**Document S1.** Figures S1 and S2 and Table S1.

**Data S1.** Aggregate per-phenotype result files, provided separately as an Excel workbook.

**Figure S1.**
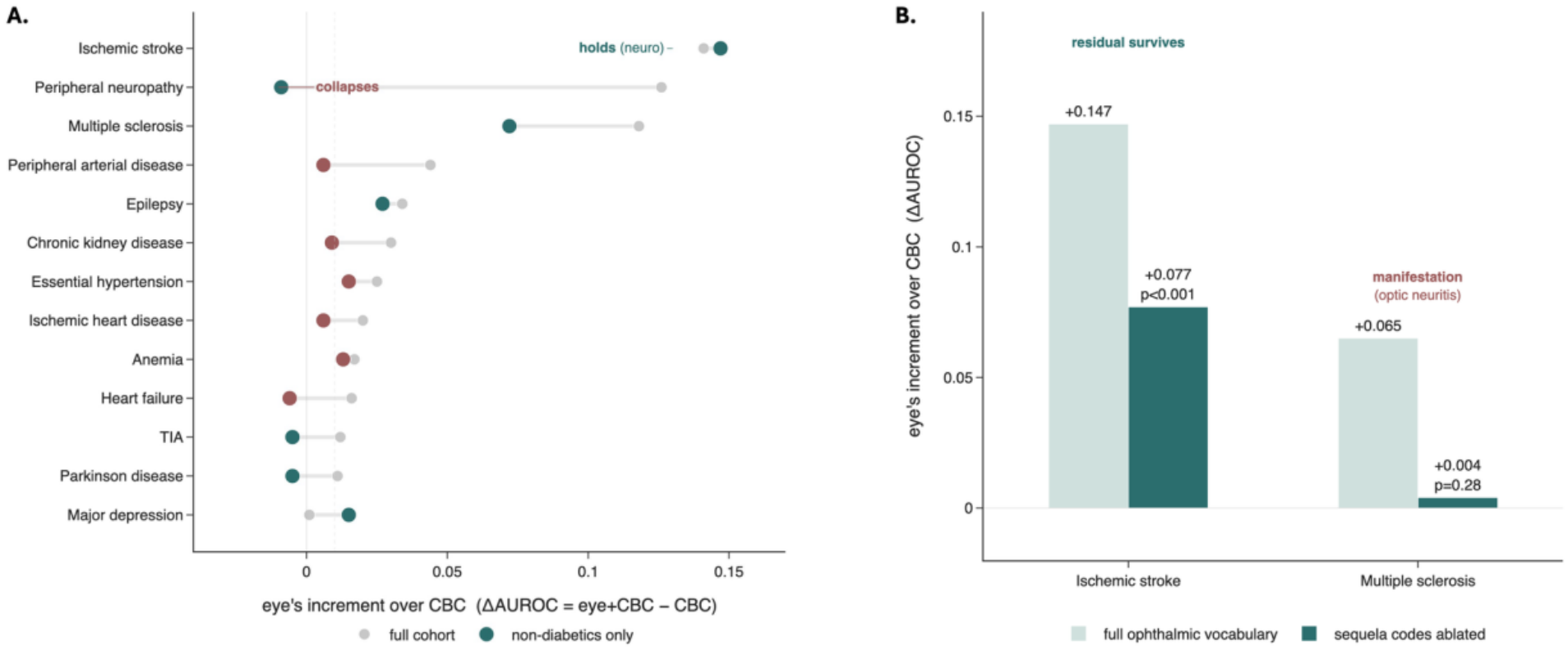
Diabetes stratification and the manifestation ablation. (A) The eye’s increment over the CBC (eye-plus-CBC minus CBC AUROC) for neurological and cardiometabolic phenotypes, in the full cohort and among patients without a diabetes diagnosis, isolating how much of the eye’s advantage re-identifies diagnosed diabetes. Non-diabetic points are teal for neurological and clay for cardiometabolic phenotypes. (B) The same comparison among patients without a diabetes diagnosis, after ablating ophthalmic codes that are downstream manifestations of the outcome, which is the reverse-causation control. Panel B scores pooled out-of-fold predictions, whereas panel A averages the five fold AUROCs, so its full-vocabulary increments differ slightly from panel A (multiple sclerosis +0.065 against +0.072). Ischemic stroke and multiple sclerosis dissociate under these two tests. The stroke increment survives both, while the multiple sclerosis signal does not survive the ablation and is withdrawn.

**Figure S2.**
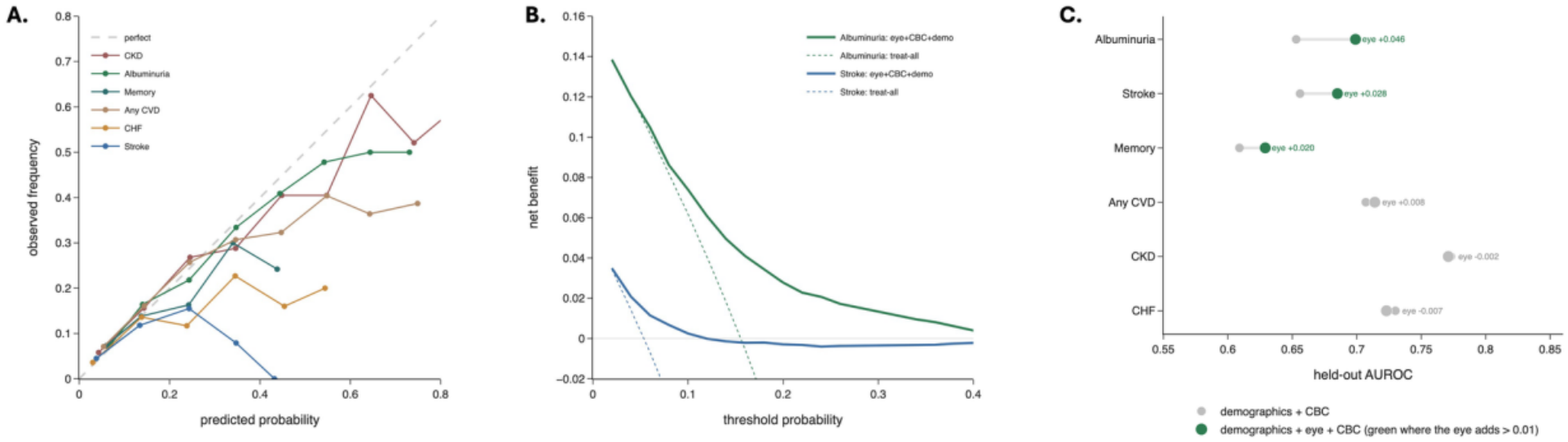
Out-of-sample clinical operating characteristics. Held-out, cross-cycle NHANES evaluation. (A) Calibration, Brier 0.05 to 0.13 and expected calibration error 0.01 to 0.03. (B) Decision curves for the eye-relevant exemplars, albuminuria, beneficial from 6% to at least 40%, and stroke, beneficial from 2% to 10%. (C) The eye’s marginal held-out AUROC, material only for albuminuria, stroke and memory and approximately zero for chronic kidney disease and heart failure.

