## Supplemental File for "Ophthalmic and hematologic data carry organ-partitioned non-redundant information about systemic disease"

### Contents



- Figure S1. Diabetes stratification and the manifestation ablation.
- Figure S2. Out-of-sample clinical operating characteristics.
- Table S1. Territory phenotype sets.
- Data S1. Aggregate per-phenotype result files, provided separately as an Excel workbook.

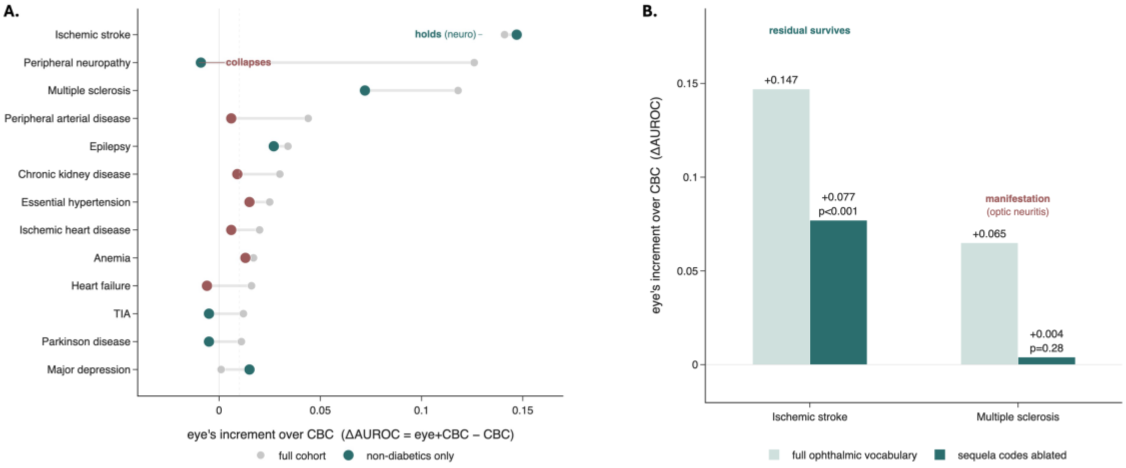



**Figure S1.** Diabetes stratification and the manifestation ablation. (A) The eye's increment over the CBC (eye-plus-CBC minus CBC AUROC) for neurological and cardiometabolic phenotypes, in the full cohort and among patients without a diabetes diagnosis, isolating how much of the eye's advantage re-identifies diagnosed diabetes. Non-diabetic points are teal for neurological and clay for cardiometabolic phenotypes. (B) The same comparison among patients without a diabetes diagnosis, after ablating ophthalmic codes that are downstream manifestations of the outcome, which is the reverse-causation control. Panel B scores pooled out-of-fold predictions, whereas panel A averages the five fold AUROCs, so its full-vocabulary increments differ slightly from panel A (multiple sclerosis +0.065 against +0.072). Ischemic stroke and multiple sclerosis dissociate under these two tests. The stroke increment survives both, while the multiple sclerosis signal does not survive the ablation and is withdrawn.

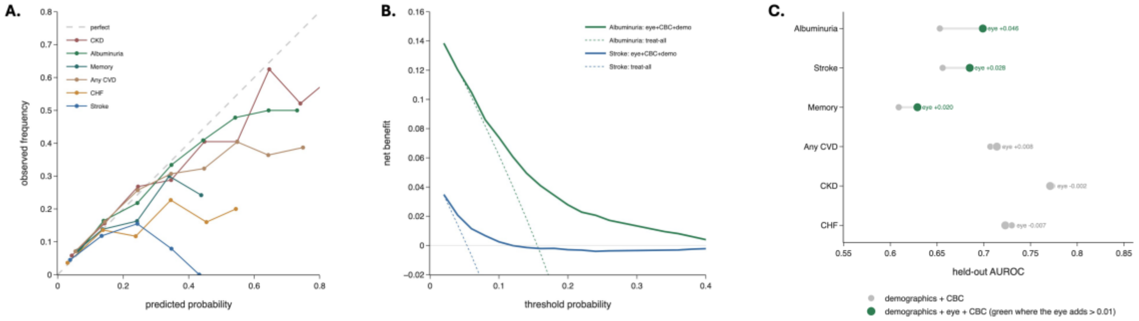


**Figure S2.** Out-of-sample clinical operating characteristics. Held-out, cross-cycle NHANES evaluation. (A) Calibration, Brier 0.05 to 0.13 and expected calibration error 0.01 to 0.03. (B) Decision curves for the eye-relevant exemplars, albuminuria, beneficial from 6% to at least 40%, and stroke, beneficial from 2% to 10%. (C) The eye's marginal held-out AUROC, material only for albuminuria, stroke and memory and approximately zero for chronic kidney disease and heart failure.

**Table S1.** Territory phenotype sets. Territories are defined by disease mechanism from the phenotype description rather than by PheCode organ group, because the PheCode grouping splits cerebrovascular disease and the dementias out of the neurological group and merges microangiopathy with coronary disease. Counts are 29 neurological and 34 microvascular or renal phenotypes concurrently, 27 and 31 index-anchored, and 2 and 4 in NHANES. Lexical matches that are not mechanistic members, namely poisonings, neoplasms, gastrointestinal ulcers, myeloproliferative disease, paralytic ileus and spondylosis without myelopathy, were excluded.

| Design | Territory | PheCode | Phenotype |
| --- | --- | --- | --- |
| **Concurrent (MIMIC-IV)** | neurological | 290 | Delirium dementia and amnestic and other cognitive disorders |
| **Concurrent (MIMIC-IV)** | neurological | 290.1 | Dementias |
| **Concurrent (MIMIC-IV)** | neurological | 290.16 | Vascular dementia |
| **Concurrent (MIMIC-IV)** | neurological | 316.1 | Polyneuropathy due to drugs |
| **Concurrent (MIMIC-IV)** | neurological | 337 | Disorders of the autonomic nervous system |
| **Concurrent (MIMIC-IV)** | neurological | 337.1 | Peripheral autonomic neuropathy |
| **Concurrent (MIMIC-IV)** | neurological | 340 | Migraine |
| **Concurrent (MIMIC-IV)** | neurological | 344 | Other paralytic syndromes |
| **Concurrent (MIMIC-IV)** | neurological | 345 | Epilepsy, recurrent seizures, convulsions |
| **Concurrent (MIMIC-IV)** | neurological | 345.1 | Epilepsy |
| **Concurrent (MIMIC-IV)** | neurological | 345.12 | Partial epilepsy |
| **Concurrent (MIMIC-IV)** | neurological | 345.3 | Convulsions |
| **Concurrent (MIMIC-IV)** | neurological | 348.2 | Cerebral edema and compression of brain |
| **Concurrent (MIMIC-IV)** | neurological | 348.8 | Encephalopathy, not elsewhere classified |
| **Concurrent (MIMIC-IV)** | neurological | 348.9 | Other conditions of brain, NOS |
| **Concurrent (MIMIC-IV)** | neurological | 351 | Other peripheral nerve disorders |
| **Concurrent (MIMIC-IV)** | neurological | 356 | Hereditary and idiopathic peripheral neuropathy |
| **Concurrent (MIMIC-IV)** | neurological | 357 | Inflammatory and toxic neuropathy |
| **Concurrent (MIMIC-IV)** | neurological | 430.2 | Intracerebral hemorrhage |
| **Concurrent (MIMIC-IV)** | neurological | 433 | Cerebrovascular disease |
| **Concurrent (MIMIC-IV)** | neurological | 433.1 | Occlusion and stenosis of precerebral arteries |
| **Concurrent (MIMIC-IV)** | neurological | 433.11 | Occlusion of cerebral arteries, with cerebral infarction |
| **Concurrent (MIMIC-IV)** | neurological | 433.12 | Cerebral atherosclerosis |
| **Concurrent (MIMIC-IV)** | neurological | 433.2 | Occlusion of cerebral arteries |
| **Concurrent (MIMIC-IV)** | neurological | 433.3 | Cerebral ischemia |
| **Concurrent (MIMIC-IV)** | neurological | 433.21 | Cerebral artery occlusion, with cerebral infarction |
| **Concurrent (MIMIC-IV)** | neurological | 433.31 | Transient cerebral ischemia |
| **Concurrent (MIMIC-IV)** | neurological | 433.5 | Cerebral aneurysm |
| **Concurrent (MIMIC-IV)** | neurological | 433.8 | Late effects of cerebrovascular disease |
| **Concurrent (MIMIC-IV)** | microvascular / renal | 401.2 | Hypertensive heart and/or |

| | | | |
|---|---|---|---|
| | | | renal disease |
| **Concurrent (MIMIC-IV)** | microvascular / renal | 401.22 | Hypertensive chronic kidney disease |
| **Concurrent (MIMIC-IV)** | microvascular / renal | 440.2 | Atherosclerosis of the extremities |
| **Concurrent (MIMIC-IV)** | microvascular / renal | 440.21 | Atherosclerosis of native arteries of the extremities with ulceration or gangrene |
| **Concurrent (MIMIC-IV)** | microvascular / renal | 440.22 | Atherosclerosis of native arteries of the extremities with intermittent claudication |
| **Concurrent (MIMIC-IV)** | microvascular / renal | 443.7 | Peripheral angiopathy in diseases classified elsewhere |
| **Concurrent (MIMIC-IV)** | microvascular / renal | 443.9 | Peripheral vascular disease, unspecified |
| **Concurrent (MIMIC-IV)** | microvascular / renal | 580.31 | Nephritis and nephropathy in diseases classified elsewhere |
| **Concurrent (MIMIC-IV)** | microvascular / renal | 580.32 | Nephritis and nephropathy with pathological lesion |
| **Concurrent (MIMIC-IV)** | microvascular / renal | 585.32 | End stage renal disease |
| **Concurrent (MIMIC-IV)** | microvascular / renal | 585.33 | Chronic kidney disease, stage III |
| **Concurrent (MIMIC-IV)** | microvascular / renal | 585.1 | Acute renal failure |
| **Concurrent (MIMIC-IV)** | microvascular / renal | 585.3 | Chronic renal failure [CKD] |
| **Concurrent (MIMIC-IV)** | microvascular / renal | 585.4 | Chronic kidney disease, stage I or II |
| **Concurrent (MIMIC-IV)** | microvascular / renal | 585.34 | Chronic kidney disease, stage IV |
| **Concurrent (MIMIC-IV)** | microvascular / renal | 586 | Other disorders of the kidney and ureters |
| **Concurrent (MIMIC-IV)** | microvascular / renal | 586.2 | Cyst of kidney, acquired |
| **Concurrent (MIMIC-IV)** | microvascular / renal | 587 | Kidney replaced by transplant |
| **Concurrent (MIMIC-IV)** | microvascular / renal | 588 | Disorders resulting from impaired renal function |
| **Concurrent (MIMIC-IV)** | microvascular / renal | 590 | Pyelonephritis |
| **Concurrent (MIMIC-IV)** | microvascular / renal | 588.2 | Secondary hyperparathyroidism (of renal origin) |
| **Concurrent (MIMIC-IV)** | microvascular / renal | 594.1 | Calculus of kidney |
| **Concurrent (MIMIC-IV)** | microvascular / renal | 681.1 | Cellulitis and abscess of fingers/toes |
| **Concurrent (MIMIC-IV)** | microvascular / renal | 681.3 | Cellulitis and abscess of arm/hand |
| **Concurrent (MIMIC-IV)** | microvascular / renal | 681.5 | Cellulitis and abscess of leg, except foot |
| **Concurrent (MIMIC-IV)** | microvascular / renal | 681.6 | Cellulitis and abscess of foot, toe |
| **Concurrent (MIMIC-IV)** | microvascular / renal | 681.7 | Cellulitis and abscess of trunk |
| **Concurrent (MIMIC-IV)** | microvascular / renal | 707 | Chronic ulcer of skin |
| **Concurrent (MIMIC-IV)** | microvascular / renal | 707.1 | Decubitus ulcer |
| **Concurrent (MIMIC-IV)** | microvascular / renal | 707.2 | Chronic ulcer of leg or foot |
| **Concurrent (MIMIC-IV)** | microvascular / renal | 710.11 | Acute osteomyelitis |
| **Concurrent (MIMIC-IV)** | microvascular / renal | 710.12 | Chronic osteomyelitis |
| **Concurrent (MIMIC-IV)** | microvascular / renal | 710.19 | Unspecified osteomyelitis |

| | | | |
|---|---|---|---|
| **Concurrent (MIMIC-IV)** | microvascular / renal | 874 | Complication of amputation stump |
| **Index-anchored, 2-year lead (MIMIC-IV)** | neurological | 356 | Hereditary and idiopathic peripheral neuropathy |
| **Index-anchored, 2-year lead (MIMIC-IV)** | neurological | 345.12 | Partial epilepsy |
| **Index-anchored, 2-year lead (MIMIC-IV)** | neurological | 348.9 | Other conditions of brain, NOS |
| **Index-anchored, 2-year lead (MIMIC-IV)** | neurological | 433.31 | Transient cerebral ischemia |
| **Index-anchored, 2-year lead (MIMIC-IV)** | neurological | 340 | Migraine |
| **Index-anchored, 2-year lead (MIMIC-IV)** | neurological | 337 | Disorders of the autonomic nervous system |
| **Index-anchored, 2-year lead (MIMIC-IV)** | neurological | 357 | Inflammatory and toxic neuropathy |
| **Index-anchored, 2-year lead (MIMIC-IV)** | neurological | 433.8 | Late effects of cerebrovascular disease |
| **Index-anchored, 2-year lead (MIMIC-IV)** | neurological | 345.1 | Epilepsy |
| **Index-anchored, 2-year lead (MIMIC-IV)** | neurological | 348.8 | Encephalopathy, not elsewhere classified |
| **Index-anchored, 2-year lead (MIMIC-IV)** | neurological | 290 | Delirium dementia and amnestic and other cognitive disorders |
| **Index-anchored, 2-year lead (MIMIC-IV)** | neurological | 345.3 | Convulsions |
| **Index-anchored, 2-year lead (MIMIC-IV)** | neurological | 290.1 | Dementias |
| **Index-anchored, 2-year lead (MIMIC-IV)** | neurological | 290.11 | Alzheimer's disease |
| **Index-anchored, 2-year lead (MIMIC-IV)** | neurological | 290.16 | Vascular dementia |
| **Index-anchored, 2-year lead (MIMIC-IV)** | neurological | 345 | Epilepsy, recurrent seizures, convulsions |
| **Index-anchored, 2-year lead (MIMIC-IV)** | neurological | 433.12 | Cerebral atherosclerosis |
| **Index-anchored, 2-year lead (MIMIC-IV)** | neurological | 433.1 | Occlusion and stenosis of precerebral arteries |
| **Index-anchored, 2-year lead (MIMIC-IV)** | neurological | 433.21 | Cerebral artery occlusion, with cerebral infarction |
| **Index-anchored, 2-year lead (MIMIC-IV)** | neurological | 433.2 | Occlusion of cerebral arteries |
| **Index-anchored, 2-year lead (MIMIC-IV)** | neurological | 433 | Cerebrovascular disease |
| **Index-anchored, 2-year lead (MIMIC-IV)** | neurological | 351 | Other peripheral nerve disorders |
| **Index-anchored, 2-year lead (MIMIC-IV)** | neurological | 348.2 | Cerebral edema and compression of brain |
| **Index-anchored, 2-year lead (MIMIC-IV)** | neurological | 332 | Parkinson's disease |
| **Index-anchored, 2-year lead (MIMIC-IV)** | neurological | 344 | Other paralytic syndromes |
| **Index-anchored, 2-year lead (MIMIC-IV)** | neurological | 433.11 | Occlusion of cerebral arteries, with cerebral infarction |
| **Index-anchored, 2-year lead (MIMIC-IV)** | neurological | 430.2 | Intracerebral hemorrhage |
| **Index-anchored, 2-year** | microvascular / renal | 440.21 | Atherosclerosis of native |

| | | | |
|---|---|---|---|
| **lead (MIMIC-IV)** | | | arteries of the extremities with ulceration or gangrene |
| **Index-anchored, 2-year lead (MIMIC-IV)** | microvascular / renal | 580.31 | Nephritis and nephropathy in diseases classified elsewhere |
| **Index-anchored, 2-year lead (MIMIC-IV)** | microvascular / renal | 707.2 | Chronic ulcer of leg or foot |
| **Index-anchored, 2-year lead (MIMIC-IV)** | microvascular / renal | 585.32 | End stage renal disease |
| **Index-anchored, 2-year lead (MIMIC-IV)** | microvascular / renal | 585.34 | Chronic kidney disease, stage IV |
| **Index-anchored, 2-year lead (MIMIC-IV)** | microvascular / renal | 587 | Kidney replaced by transplant |
| **Index-anchored, 2-year lead (MIMIC-IV)** | microvascular / renal | 874 | Complication of amputation stump |
| **Index-anchored, 2-year lead (MIMIC-IV)** | microvascular / renal | 681.5 | Cellulitis and abscess of leg, except foot |
| **Index-anchored, 2-year lead (MIMIC-IV)** | microvascular / renal | 710.12 | Chronic osteomyelitis |
| **Index-anchored, 2-year lead (MIMIC-IV)** | microvascular / renal | 681.6 | Cellulitis and abscess of foot, toe |
| **Index-anchored, 2-year lead (MIMIC-IV)** | microvascular / renal | 443.7 | Peripheral angiopathy in diseases classified elsewhere |
| **Index-anchored, 2-year lead (MIMIC-IV)** | microvascular / renal | 440.2 | Atherosclerosis of the extremities |
| **Index-anchored, 2-year lead (MIMIC-IV)** | microvascular / renal | 710.19 | Unspecified osteomyelitis |
| **Index-anchored, 2-year lead (MIMIC-IV)** | microvascular / renal | 710.11 | Acute osteomyelitis |
| **Index-anchored, 2-year lead (MIMIC-IV)** | microvascular / renal | 585.33 | Chronic kidney disease, stage III |
| **Index-anchored, 2-year lead (MIMIC-IV)** | microvascular / renal | 443.9 | Peripheral vascular disease, unspecified |
| **Index-anchored, 2-year lead (MIMIC-IV)** | microvascular / renal | 588 | Disorders resulting from impaired renal function |
| **Index-anchored, 2-year lead (MIMIC-IV)** | microvascular / renal | 585.3 | Chronic renal failure [CKD] |
| **Index-anchored, 2-year lead (MIMIC-IV)** | microvascular / renal | 707 | Chronic ulcer of skin |
| **Index-anchored, 2-year lead (MIMIC-IV)** | microvascular / renal | 401.2 | Hypertensive heart and/or renal disease |
| **Index-anchored, 2-year lead (MIMIC-IV)** | microvascular / renal | 401.22 | Hypertensive chronic kidney disease |
| **Index-anchored, 2-year lead (MIMIC-IV)** | microvascular / renal | 590 | Pyelonephritis |
| **Index-anchored, 2-year lead (MIMIC-IV)** | microvascular / renal | 585.1 | Acute renal failure |
| **Index-anchored, 2-year lead (MIMIC-IV)** | microvascular / renal | 580.32 | Nephritis and nephropathy with pathological lesion |
| **Index-anchored, 2-year lead (MIMIC-IV)** | microvascular / renal | 681.3 | Cellulitis and abscess of arm/hand |
| **Index-anchored, 2-year lead (MIMIC-IV)** | microvascular / renal | 707.1 | Decubitus ulcer |
| **Index-anchored, 2-year lead (MIMIC-IV)** | microvascular / renal | 681.1 | Cellulitis and abscess of fingers/toes |
| **Index-anchored, 2-year lead (MIMIC-IV)** | microvascular / renal | 586.2 | Cyst of kidney, acquired |
| **Index-anchored, 2-year** | microvascular / renal | 586 | Other disorders of the |

| | | | |
| --- | --- | --- | --- |
| **lead (MIMIC-IV)** | | | kidney and ureters |
| **Index-anchored, 2-year lead (MIMIC-IV)** | microvascular / renal | 594.1 | Calculus of kidney |
| **Index-anchored, 2-year lead (MIMIC-IV)** | microvascular / renal | 681.7 | Cellulitis and abscess of trunk |
| **NHANES** | neurological | | Stroke |
| **NHANES** | neurological | | Memory/confusion problem |
| **NHANES** | microvascular / renal | | CKD (eGFR<60) |
| **NHANES** | microvascular / renal | | Low albumin |
| **NHANES** | microvascular / renal | | Albuminuria (ACR≥30) |
| **NHANES** | microvascular / renal | | Weak/failing kidneys |
